# Artificial intelligence–based multi-agent multimodal large language model decision support with intra-patient retrieval for patient-level colonoscopy interpretation: a retrospective two-centre evaluation

**DOI:** 10.64898/2026.11.30.26369325

**Authors:** Tong Wu, Zhenxing Cheng, Weijia Zhai

**Author notes:** Corresponding author: Zhenxing Cheng, Department of Gastroenterology, First Affiliated Hospital of Anhui Medical University, Hefei, Anhui Province, 230022, China. **Author email addresses:** Tong Wu, Zhenxing Cheng, Weijia Zhai: 2445011355@stu.ahmu.edu.cn.

## Abstract

**Objective:** Patient-level colonoscopy interpretation requires integrating many endoscopic images, pathology-oriented evidence, and treatment-support considerations, yet long image sets are heterogeneous and difficult to ground. This study aimed to determine whether multi-agent task decomposition with intra-patient visual retrieval improves artificial intelligence (AI)-assisted decision support for patient-level colonoscopy interpretation compared with single-agent and multi-agent configurations in a retrospective two-centre setting.

**Methods:** We retrospectively reviewed patients who underwent colonoscopy with a paired pathology report at the First Affiliated Hospital of University of Science and Technology of China (USTC; Anhui Provincial Hospital) and an Anhui Medical University-affiliated hospital between January 2023 and December 2024. The objective cohort comprised 641 patients, and a blinded subset of 200 cases (100 per centre) was scored independently by three gastroenterologists. A multi-agent Dual-RAG decision-support framework combining intra-patient visual retrieval with external knowledge retrieval was compared with single-agent and multi-agent configurations across five multimodal large language models (GPT-5.2, Claude Sonnet 4.6, Gemini 3.1 Pro Preview, Qwen3.5-Plus, and Doubao-Seed-1.8) under identical decoding and evaluation settings. The primary parameters were entity recall and entity F1 against pathology-report reference standards and the expert-rated overall recommendation score (M6); secondary parameters included precision, inter-rater reliability, and token consumption per case. Results were reported as mean±SD, with inter-rater reliability assessed using ICC(2,1) and Pearson correlations.

**Results:** Compared with single-agent and multi-agent configurations, Dual-RAG achieved higher objective agreement (entity recall 0.590±0.076 vs 0.196±0.049 and 0.185±0.045; entity F1 0.578±0.047 vs 0.179±0.034 and 0.264±0.050) and higher expert-rated overall recommendation (M6 5.25±1.82 vs 3.35±1.54 and 4.23±1.62; inter-rater ICC(2,1) 0.846; pairwise Pearson r 0.886–0.933), while consuming fewer tokens per case. Trends were consistent across base models and centres.

**Conclusion:** In this retrospective two-centre evaluation, combining multi-agent task decomposition with intra-patient visual retrieval and external knowledge retrieval improved patient-level colonoscopy decision-support quality across five multimodal large language models.

**Highlights:**

- A multi-agent Dual-RAG framework supports patient-level colonoscopy interpretation.
- Intra-patient visual retrieval selects case-specific evidence from each image set.
- Dual-RAG improved pathology-report agreement over single- and multi-agent baselines.
- Blinded experts rated Dual-RAG treatment support highest across two centres.
- Gains were obtained with lower token use in a retrospective two-centre study.

**Graphical abstract:** 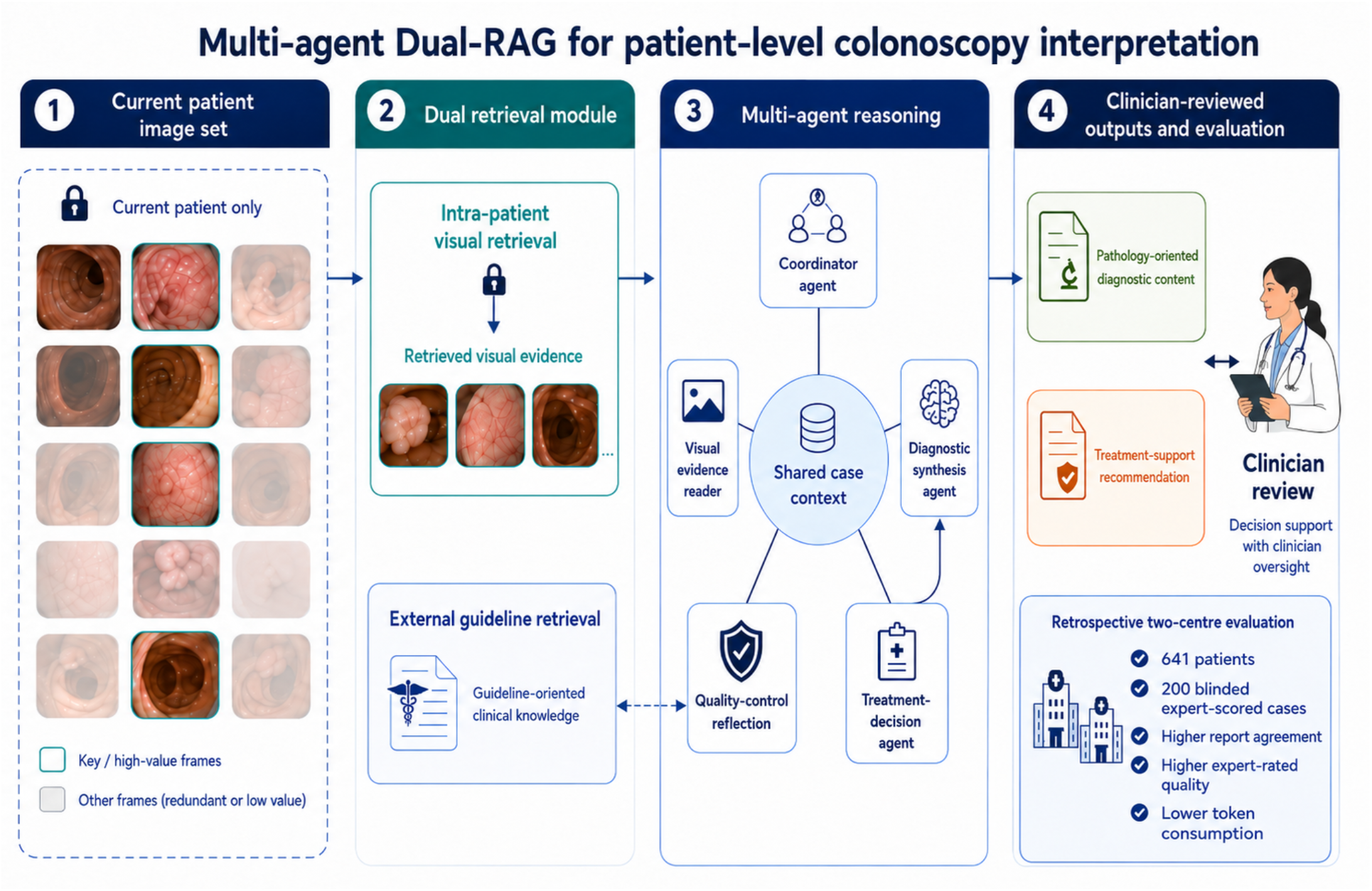

## 1. Introduction

Colorectal cancer is among the leading causes of cancer death globally [1,2]. Colonoscopy is central to this continuum, supporting screening, mucosal inspection, biopsy, resection, histopathological correlation, and surveillance planning [1]. Examination quality matters: higher adenoma detection rates are associated with lower post-colonoscopy cancer and death, whereas tandem-colonoscopy studies show adenomas, advanced adenomas, and serrated lesions can be missed [3,4]. Management is not determined by detection alone; surveillance and treatment decisions depend on lesion number, size, histology, dysplasia, resection completeness, and patient-level context [5,6]. These features make colonoscopy interpretation a patient-level synthesis problem rather than a series of isolated image classifications.

Artificial intelligence in colonoscopy has been studied most extensively as computer-aided detection and diagnosis, with the strongest evidence for real-time polyp and adenoma detection. In a double-blind randomized trial, a deep-learning detection system increased the adenoma detection rate versus sham assistance [7]. Meta-analyses similarly report increased polyp or adenoma detection with computer-aided detection, although effects on advanced neoplasia, procedure-level harms, and long-term outcomes require careful interpretation [8,9]. These trials are important comparators, but many systems remain focused on frame-level alerts, lesion localization, or characterization and are less aligned with integrating a complete examination, pathology evidence, and guideline considerations into patient-level diagnostic and treatment-support language.

The patient-level colonoscopy image-set problem differs from single-image interpretation. A single examination yields many images of uneven quality and informativeness, and the findings that determine management are often confined to a few frames that must be read together with the corresponding pathology results. Passing long sequences directly to a multimodal model is inefficient: much context is redundant while the most informative images are a small fraction, and long inputs dilute salient evidence and raise cost. A decision-support system thus needs to select case-specific visual evidence while preserving examination-level context.

Medical foundation models and vision-language systems broaden the basis for such decision support, with generalist medical AI interpreting multiple modalities and biomedical vision-language models addressing image and text tasks within shared model families [10,11]. Medical large language models also perform strongly on selected question-answering and clinician-rated tasks, particularly with structured refinement or retrieval-based verification [12]. Because the task combines visual evidence, clinical language, and management reasoning, benchmark performance does not remove the need for safeguards; studies of large language models in clinical decision-making document vulnerabilities in factual accuracy, guideline adherence, information ordering, and workflow integration [13]. For colonoscopy, these limitations argue for explicit grounding, constrained retrospective evaluation, transparent comparison with clinical baselines, and clinician oversight.

Retrieval and multi-agent reasoning offer two directions for addressing these constraints. Retrieval-augmented generation conditions language generation on retrieved evidence rather than parametric memory alone [14]. In medicine, retrieval connects generated answers to external knowledge or guidelines but does not guarantee correctness and may add errors if the retrieved context is incomplete or poorly weighted [15,16]. In colonoscopy it is important to distinguish external knowledge retrieval from intra-patient visual retrieval: external retrieval supplies guideline or knowledge context from outside the case, whereas intra-patient visual retrieval restricts the search to images from the same patient to select case-specific visual evidence for diagnostic synthesis. Multi-agent systems add a complementary strategy, separating visual review, diagnostic synthesis, consistency checking, and treatment-support generation into coordinated roles evaluated in medical decision-support settings [17].

In this study, we evaluated a multi-agent, dual-retrieval decision-support framework for patient-level colonoscopy interpretation in a retrospective two-centre setting, combining multi-agent task decomposition, intra-patient visual retrieval from the current image set, and external knowledge retrieval for guideline-oriented treatment support. It was compared with single-agent and multi-agent configurations across multiple base multimodal models. Objective pathology-report metrics assessed agreement with pathology-report reference standards and blinded expert scoring assessed treatment-support outputs, with additional cross-model, cross-centre, computational cost, and reliability analyses. The study tested whether task decomposition and intra-patient visual retrieval improved retrospective decision-support performance, without implying prospective validation or autonomous use. The evaluation was framed around implementation-relevant questions for endoscopy practice, including whether the framework can operate within existing reporting workflows at acceptable computational cost and how its outputs should be supervised by clinicians.

## 2. Materials and methods

### 2.1. Study design and data sources

This retrospective two-centre study evaluated a medical AI decision-support system for patient-level colonoscopy interpretation and treatment-support generation, using de-identified data from the First Affiliated Hospital of USTC (Anhui Provincial Hospital) and an Anhui Medical University-affiliated hospital. The objective cohort comprised 641 patients (508 USTC, 133 Anhui); the workflow is in Figure 1 and Table 1.

**Figure 1.**
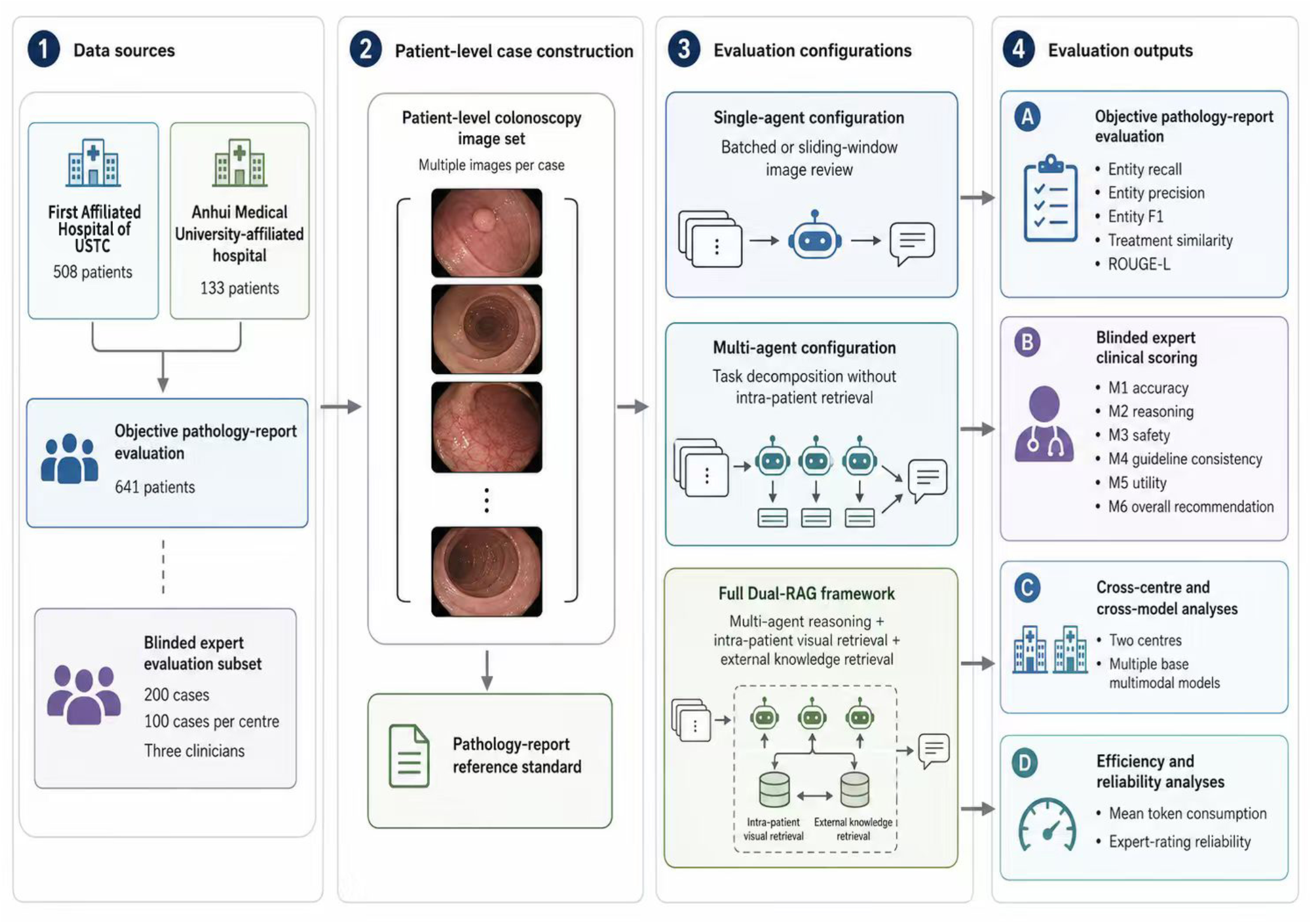
Study workflow and evaluation design. The retrospective two-centre evaluation used patient-level colonoscopy image sets with pathology-report reference standards. Three system configurations were compared: a single-agent configuration, a multi-agent configuration without intra-patient visual retrieval, and the full Dual-RAG framework. Evaluation included objective pathology-report metrics, blinded expert clinical scoring, cross-centre and cross-model analyses, computational cost, and expert-rating reliability. Linked histopathology reports were used only to construct the evaluation reference standard and were not provided as model input.

**Table 1.** Cohort and evaluation design.

| **Data source** | **Evaluation role** | **Patients in objective evaluation** | **Cases in blinded expert evaluation** | **Reference standard / evaluation** | **Main use** |
|---|---|---|---|---|---|
| First Affiliated Hospital of USTC | Main/internal cohort | 508 | 100 | Pathology-report reference standard; blinded clinician scoring | Objective report evaluation; expert clinical scoring |
| Anhui Medical University-affiliated hospital | External validation cohort | 133 | 100 | Pathology-report reference standard; blinded clinician scoring | Cross-centre evaluation; expert clinical scoring |
| Total | Two-centre retrospective evaluation | 641 | 200 | Pathology-report reference standard; three independent clinicians | Pooled objective and expert analyses |

Consecutive patients were identified from the endoscopy reporting system and the linked electronic pathology database of the two participating centres between January 2023 and December 2024. Data were exported after de-identification, and each patient-level examination constituted the unit of analysis. The cohort was evaluated under three system configurations (single-agent, multi-agent, and Dual-RAG; Section 2.5) across two evaluation tracks: an objective track comparing generated reports with pathology-report reference standards, and an expert track using blinded clinician scoring of treatment-support outputs (Figure 1, Table 1). Cases were included if they contained a patient-level colonoscopy image set from a complete colonoscopy with documented caecal intubation and at least 20 stored images, together with a corresponding histopathology report linked to the same procedure. Cases were excluded if the image set was of insufficient quality or quantity for review (n=46), if no pathology report could be linked to the examination (n=31), if duplicate examinations of the same patient occurred within the enrolment window (the first examination was retained; n=14), or if procedural records were incomplete (n=10). Of 742 patients screened, 641 patients (508 from USTC and 133 from the Anhui Medical University-affiliated hospital) entered the objective evaluation, from which 200 cases (100 per centre) were selected by computer-generated random sampling stratified by centre for the blinded expert evaluation (Figure 1). Exclusion counts were pooled across the two centres because of the small numbers in each category.

The study was approved by the Medical Research Ethics Committee of the First Affiliated Hospital of University of Science and Technology of China (Anhui Provincial Hospital), the coordinating centre (approval no. 2025KY582; approved 26 November 2025), and the ethics committee of the Anhui Medical University-affiliated hospital accepted the coordinating centre’s approval through local ethics reliance procedures in accordance with institutional requirements (acknowledgement no. LL-2025-114). The requirement for written informed consent was waived by the approving committees because the study used only de-identified retrospective data, involved no prospective patient contact, intervention, or biospecimen collection, and did not influence clinical care.

All inputs were patient-level colonoscopy image sets. The system was evaluated per patient: one track compared generated reports against pathology reports, another assessed treatment-support outputs by blinded clinician scoring.

All data were de-identified, and the study is an evaluation of decision-support performance rather than prospective validation. Details of ethics approval and the informed-consent waiver are provided below.

These colonoscopy datasets partially overlap with those in a companion manuscript submitted to Gastrointestinal Endoscopy that evaluates a different method (a multiple-instance visual bottleneck for image-sequence classification and report generation) and reports distinct primary outcomes; the two papers share no figures or tables. Neither centre’s data, including the examinations shared with the companion study, were used for model training or prompt optimization: all base models were accessed through vendor interfaces in inference-only mode, and no case-specific prompt optimization was performed at any stage.

### 2.2. Cohort definition and reference standards

Eligible cases required a patient-level colonoscopy image set and a corresponding pathology report, which served as the reference standard. The analysis assessed whether the generated report captured clinically relevant pathology-report content at the patient level.

A blinded expert subset of 200 cases (100 per centre) assessed treatment-support outputs, each scored independently by three clinicians under blinded conditions. This was distinct from the objective track: pathology reports anchored the diagnostic reference standard, whereas clinician scoring assessed treatment-support quality.

### 2.3. System architecture

For each case, the input was a patient-level colonoscopy image set and the outputs were pathology-oriented diagnostic content and treatment-support recommendations. The architecture organized visual-evidence review, diagnostic synthesis, consistency checking, and treatment-support generation as separable but connected steps (Figure 2).

**Figure 2.**
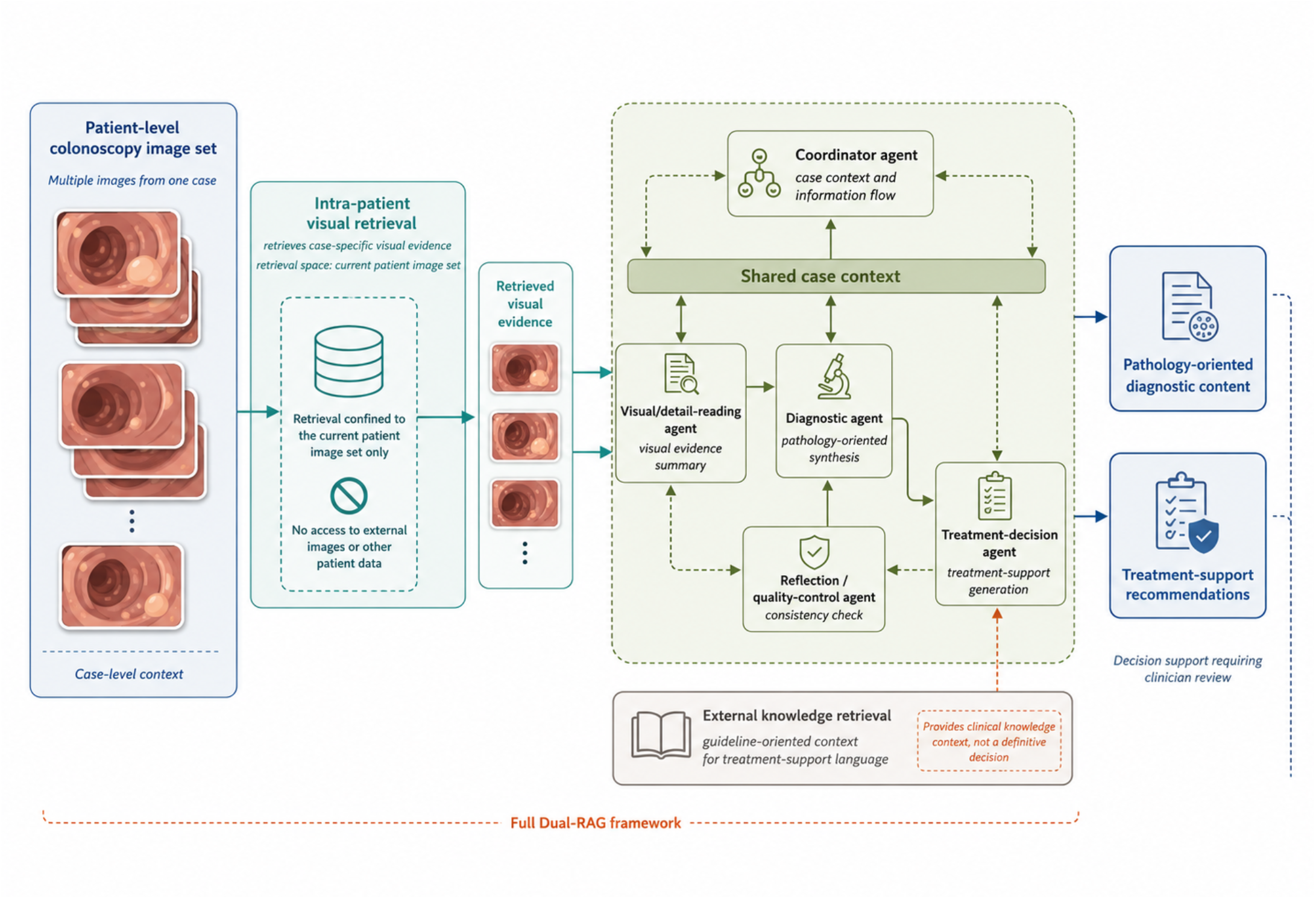
Multi-agent Dual-RAG architecture for patient-level colonoscopy decision support. The framework restricts visual retrieval to the current patient-level colonoscopy image set, while external knowledge retrieval provides guideline-oriented context for treatment-support generation. Retrieved visual evidence, shared case context, and multi-agent task decomposition support the generation of pathology-oriented diagnostic content and treatment-support recommendations for clinician review.

The multi-agent structure was inspired by multidisciplinary review while remaining decision support rather than a replacement for clinician judgment. A coordinator agent maintained case-level context; a visual/detail-reading agent selected and summarized colonoscopy evidence; a diagnostic agent synthesized pathology-oriented findings from retrieved images and accumulated text; a reflection/quality-control agent checked consistency and prompted reassessment; and a treatment-decision agent combined the diagnosis with retrieved guideline knowledge to generate recommendations.

This decomposition avoided requiring a single model call to perform image triage, diagnostic interpretation, consistency checking, and treatment planning simultaneously, so outputs were generated from a shared case context rather than isolated frame-level predictions.

Within each experimental configuration, all specialized agents shared the same underlying backbone model, so that differences between configurations reflected the organization of reasoning rather than differences in model capability; backbone identity was varied only in the cross-model analyses (Section 2.5). The multi-agent coordination process proceeded through structured handoffs. The coordinator agent initialized a shared case record, dispatched the image set to the visual-reading agent, and integrated each intermediate output into the record. Every specialized agent received the accumulated case record and returned a structured output—an image-selection rationale, a findings summary, or a diagnostic statement—that was appended to the shared context before the next agent was invoked. The reflection agent then reviewed the accumulated record for internal contradictions, such as discordant findings between agents or management statements unsupported by the synthesized diagnosis; when an inconsistency was detected, the coordinator requested one targeted revision from the responsible agent, with a maximum of two reflection rounds per case. The final diagnostic content was taken from the last revised output of the diagnostic agent, and the final treatment-support recommendation was generated by the treatment-decision agent from the revised diagnosis and the retrieved guideline context. If outputs remained inconsistent after the second reflection round, the case was flagged for review rather than reconciled automatically. When the synthesized diagnostic content conflicted with retrieved guideline statements, the diagnosis remained anchored to the case-level image and pathology-oriented findings, and the guideline context was used to inform the surveillance and management wording of the recommendation; conflicts that could not be reconciled in this way were flagged for clinician review rather than overridden automatically.

Prompt templates were fixed across cases and configurations, and no case-specific prompt tuning was performed. All base models received identical preprocessing and message formats, so that configuration-level and model-level comparisons were not confounded by implementation differences.

### 2.4. Intra-patient visual retrieval and external knowledge retrieval

The retrieval design had two components. Intra-patient visual retrieval was confined to the current patient image set to select case-specific visual evidence during reasoning, whereas external knowledge retrieval separately supplied guideline-oriented context for treatment-support generation [5,6]. Thus, visual retrieval selected evidence from the current case, whereas external retrieval supplied clinical knowledge context outside the patient image set.

For case *i*, the patient-level image set was represented as a collection of colonoscopy images:

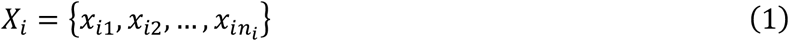

Each image in the patient-level set was encoded into a vector representation:

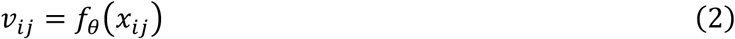

At reasoning step *t*, the active agent state or query context was encoded as a retrieval query:

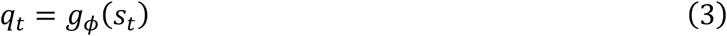

The relevance of image *j* from patient *i* at step *t* was estimated using cosine similarity:

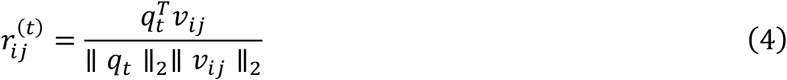

The retrieved image subset was then selected by applying Top-K retrieval within the current patient-level image set:

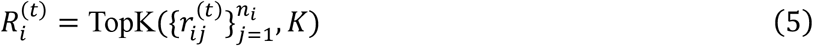

The multimodal foundation model generated the step-level output from the query, retrieved image subset, and accumulated textual context:

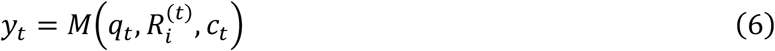

In these expressions, *x_i_*_j_ denotes the *j*-th colonoscopy image from patient *i*, *f_θ_* denotes the image encoder, *s_t_* denotes the agent state or query context at reasoning step *t*, and *g_φ_* denotes the text/query encoder. *R_i_*^(*t*)^ denotes the retrieved image subset, *c_t_* denotes the textual context accumulated by the agents, and *M* denotes the multimodal foundation model used for generation.

This intra-patient mechanism differs from external retrieval-augmented generation because the retrieval space is confined to one patient rather than a document corpus [14]. The purpose is to focus model attention on case-specific visual evidence while preserving patient-level interpretation. Retrieval can be repeated across reasoning steps, allowing later agents to request additional visual evidence when the accumulated context suggests uncertainty or a need for more specific image review.

External knowledge retrieval served a different purpose: after diagnostic content was synthesized, external knowledge retrieval supplied clinical knowledge for treatment recommendations. This anchored treatment-support language to recognized guidance but does not guarantee correctness; outputs require clinician review. To make the retrieval procedures reproducible, image and query embeddings were computed with a contrastively pretrained vision-language encoder (CLIP ViT-L/14; 768-dimensional joint embedding space), used without task-specific fine-tuning. At each retrieval step, the active agent’s query context was encoded by the text encoder, with query contexts longer than the encoder context window truncated to at most 75 tokens and compared with all image embeddings of the same patient by cosine similarity; the Top-K = 8 highest-scoring images with a similarity of at least 0.20 were returned, and retrieval could be invoked at the start of each agent turn or on explicit request by an agent, up to three retrieval rounds per case. Top-K was fixed a priori at 8 for all cases and reasoning steps and did not scale with image-set size, balancing retrieval coverage against context dilution within the agents’ input budget; when fewer than eight candidate images exceeded the similarity threshold, only the qualifying images were returned. External knowledge retrieval drew on a curated corpus of publicly available post-polypectomy surveillance guidelines [5,6], split into passages of at most 75 tokens, within the 77-token context limit of the CLIP text encoder, and embedded with the same text encoder; the five highest-scoring passages were provided to the treatment-decision agent after diagnostic synthesis. All model calls used fixed decoding settings (temperature 0.2, top-p 0.9, maximum 2,048 output tokens per call), and the orchestration pipeline was implemented in Python with fixed message templates across configurations.

### 2.5. Experimental configurations and base models

The design compared three configurations. Group A used a single-agent strategy in which the image set was processed through batched or sliding-window review before generating outputs, a direct model-centred approach without explicit task decomposition or retrieval.

Group B used a multi-agent configuration without intra-patient visual retrieval, decomposing the task across agent roles for visual review, diagnostic synthesis, consistency checking, and treatment-support generation. Group B retained the same external knowledge retrieval component and settings as Group C, so that the contrast between Groups B and C isolates the contribution of intra-patient visual retrieval. By contrast, the difference between Groups A and B reflects the combined effect of multi-agent organization and external knowledge retrieval.

Group C was the full Dual-RAG framework, combining multi-agent reasoning with intra-patient visual retrieval and external knowledge retrieval. The configurations were implemented across the base models GPT-5.2, Claude Sonnet 4.6, Gemini 3.1 Pro Preview, Qwen3.5-Plus, and Doubao-Seed-1.8; comparative performance is reported in the Results.

The five base models were selected to represent the principal families of multimodal large language models accessible through application programming interfaces at the time of evaluation: two frontier proprietary models from different vendors (GPT-5.2 and Claude Sonnet 4.6), one multimodal model in open preview release (Gemini 3.1 Pro Preview), and two widely deployed models developed in China with different training lineages (Qwen3.5-Plus and Doubao-Seed-1.8). All five accept image input through their application programming interfaces and cover heterogeneous pre-training data, alignment approaches, and serving implementations, so that conclusions about the framework would not depend on a single vendor. Exact versions, access interfaces, and decoding settings are summarized in Table 3; the evaluation used the interface versions available between March and June 2026, and the model identifier was logged for every call.

To keep the comparison among single-agent, multi-agent, and Dual-RAG configurations methodologically fair, all configurations used the same backbone versions, identical decoding settings, the same de-identified input image sets, and the same evaluation procedures and metrics. Because the configurations differ in the number of model calls per case by design, fairness was assessed not by equalizing inference budgets but by reporting token consumption per case alongside performance, so that the accuracy of each configuration can be interpreted together with its computational cost (Section 2.8). No configuration received additional prompt optimization, and each was run once per case without self-consistency sampling.

### 2.6. Objective pathology-report evaluation

For the objective track, pathology-oriented reports generated by the system were compared with the corresponding pathology-report reference standards, focusing on patient-level agreement. Metrics captured both structured pathology entities and report-level textual similarity, recognizing that automatic metrics do not fully represent clinical judgment.

Entity-level performance used precision, recall, and F1. True positives were pathology-relevant entities correctly identified in the generated report, false positives were generated entities unsupported by the reference, and false negatives were reference entities omitted. Entities comprised five pathology-report categories: lesion location, lesion size, morphological type, histopathological diagnosis, and surveillance recommendation. Surveillance recommendation entities were coded only when the pathology report stated an explicit follow-up interval or surveillance instruction, so that every reference entity was anchored to a statement in the pathology report. Generated and reference entities were extracted with the same template-based parser, normalized through a curated synonym table, and matched by exact string equality within each category after normalization. Negated findings (for example, statements such as ‘no polyp’ or ‘no evidence of malignancy’) were removed from both entity sets by the template parser. Entities were matched within each recorded lesion location: in patients with multiple lesions, a generated entity was counted as a true positive only when its category and recorded location matched a reference entity, and mismatches were counted as one false positive and one false negative. Lesions described endoscopically but not sampled contributed no histopathological reference entity, because only pathology-report content constituted the reference standard; when the endoscopic impression and the pathology report disagreed, the pathology report was used as the reference standard as the definitive tissue diagnosis. Histological uncertainty in the pathology report, such as ‘suspicious for’ or ‘indefinite for’ wording, was retained verbatim as its own histopathological entity and matched by the same rules. For example, for a reference entity ‘tubular adenoma with low-grade dysplasia, 8 mm, ascending colon’, a generated entity with the same normalized category, location, and histology was a true positive, whereas a generated ‘hyperplastic polyp’ for the same lesion was a false positive and simultaneously a false negative for the omitted adenoma entity. Treatment references were established from the guideline-based surveillance or management recommendation corresponding to the reference pathology report, derived from the same fixed guideline corpus before any model outputs were generated, and when information required for a recommendation was missing from the case record, the treatment-decision agent was instructed to state the limitation explicitly rather than infer the missing information. Precision, recall, and F1 were calculated as follows:

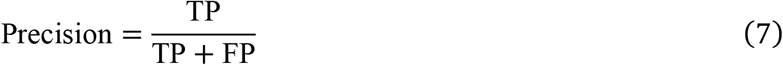

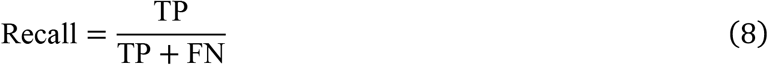

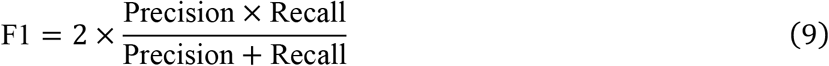

ROUGE-L measured report-level text overlap via the longest common subsequence between generated and reference reports [18]. This metric was included to provide a standardized measure of textual similarity, but it was interpreted alongside entity-level metrics because surface overlap alone may not capture clinically important omissions or substitutions.

For objective semantic comparison of treatment-support content, paired generated and reference texts were embedded and compared by cosine similarity when reference text was available. The generated text was the treatment-support section of each generated report, and the reference text was the guideline-based surveillance or management recommendation corresponding to the reference pathology report, derived using the same guideline corpus as for external knowledge retrieval and fixed before any model outputs were generated; both texts were truncated to at most 75 tokens and embedded with the same text encoder used for retrieval. Cosine similarity was calculated as:

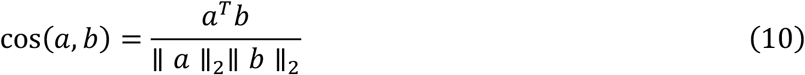

Here, *a* and *b* denote vector representations of the generated and reference treatment-support texts, respectively.

### 2.7. Blinded expert clinical evaluation

Expert raters assessed the clinical quality of treatment-support outputs beyond automatic metrics. For each of the 200 cases, outputs were scored independently by three gastroenterology clinicians with more than 10 years of experience under blinded conditions.

Expert scoring used six predefined dimensions on a 1-10 scale: M1 diagnostic accuracy, M2 reasoning quality, M3 safety, M4 guideline consistency, M5 clinical utility, and M6 overall recommendation. For each dimension, scores of 1-3 indicated outputs judged incorrect, unsafe, or unusable without complete rewriting; 4-6 indicated partially correct outputs requiring substantial clinician review and correction; and 7-10 indicated largely correct outputs requiring only minor verification, with intermediate values reflecting the judged frequency and severity of errors within the output.

Clinician scoring was an expert assessment of decision-support output quality within a retrospective design, not evidence of clinical adoption or outcome improvement. Scores were summarized at the case, model, and architecture-group levels.

### 2.8. Statistical and efficiency analyses

Group-level performance was reported as mean±standard deviation (mean±SD), with objective metrics to three decimals and expert scores to two decimals. Analyses were retrospective and descriptive unless a formal statistical test was prespecified; the study was designed as a prespecified descriptive comparison, and no unadjusted hypothesis tests were applied across the many metrics and subgroups to avoid multiplicity-driven overinterpretation. Unless otherwise specified, mean±SD summarizes per-case values within each architecture group: for each case, metric values were first averaged across the five base models and expert-dimension scores across the three raters, and the reported mean±SD describes case-to-case variability of these per-case averages rather than standard errors of the group means, with model-level results reported separately in the cross-model analyses. Entity-level metrics were computed per case and averaged across cases within each architecture group (case-level macro averaging). Because the same cases contribute observations under multiple models and configurations, paired comparisons would require a prespecified repeated-measures analysis plan; such a plan was not part of the prespecified descriptive analysis of this retrospective evaluation, and formal paired uncertainty estimates are therefore deferred to the prospective validation study. Repeated observations of the same case under different models or configurations were treated as repeated measures and are reported descriptively.

Cross-model analyses compared the same configurations across the five base models, and cross-centre analyses compared USTC and the Anhui hospital, describing consistency across available models and centres rather than establishing broad prospective generalizability.

Inter-rater reliability was assessed using ICC(2,1), a two-way random-effects single-measure model [19]. ICC(2,1) was computed for each expert-scored dimension on the blinded expert subset, with the rated case outputs as targets and the three clinicians as raters. Pairwise Pearson correlations were additionally calculated for M6 overall recommendation scores between each pair of clinicians. These analyses quantified agreement among expert raters but did not replace the need for clinical interpretation of individual treatment-support outputs.

Efficiency was assessed as mean token consumption per case by base model and architecture group, characterizing computational cost and feasibility burden. Token-efficiency analyses were not clinical outcome measures, and no clinical inference was based on token consumption.

To characterize computational cost alongside performance, the mean number of model calls and the mean token consumption per case were summarized by architecture group. Counts referred to multimodal large language model inference calls only; image-embedding computations performed by the retrieval encoder were not counted as model calls. Because the configurations differ in the number of model calls per case by design, token consumption was interpreted as a feasibility measure rather than an equalized inference budget, and all accuracy comparisons were made under identical decoding and evaluation settings. Reported token consumption included all agent calls and counted both text and image-derived input tokens billed by the vendor interfaces together with generated output tokens, whereas image-embedding computations by the retrieval encoder were not counted as model calls.

## 3. Results

### 3.1. Cohort and evaluation overview

The retrospective evaluation included 641 patients with patient-level colonoscopy image sets and pathology-report reference standards (508 from the USTC cohort, 133 from the Anhui Medical University-affiliated hospital). A separate blinded expert subset of 200 cases (100 per centre) assessed treatment-support outputs by clinician scoring (Table 1).

The objective track quantified agreement between generated reports and pathology-report reference standards; the expert track assessed treatment-support quality. Demographic and lesion-distribution variables were unavailable for baseline stratification.

### 3.2. Objective pathology-report performance

Across architecture groups, the full Dual-RAG configuration had the highest mean entity recall, F1, treatment similarity, and ROUGE-L. Figure 3 summarizes the five objective metrics across base models and groups: recall (Figure 3A), precision (Figure 3B), F1 (Figure 3C), treatment cosine similarity (Figure 3D), and ROUGE-L (Figure 3E). Group summaries are in Supplementary Table 1.

**Figure 3.**
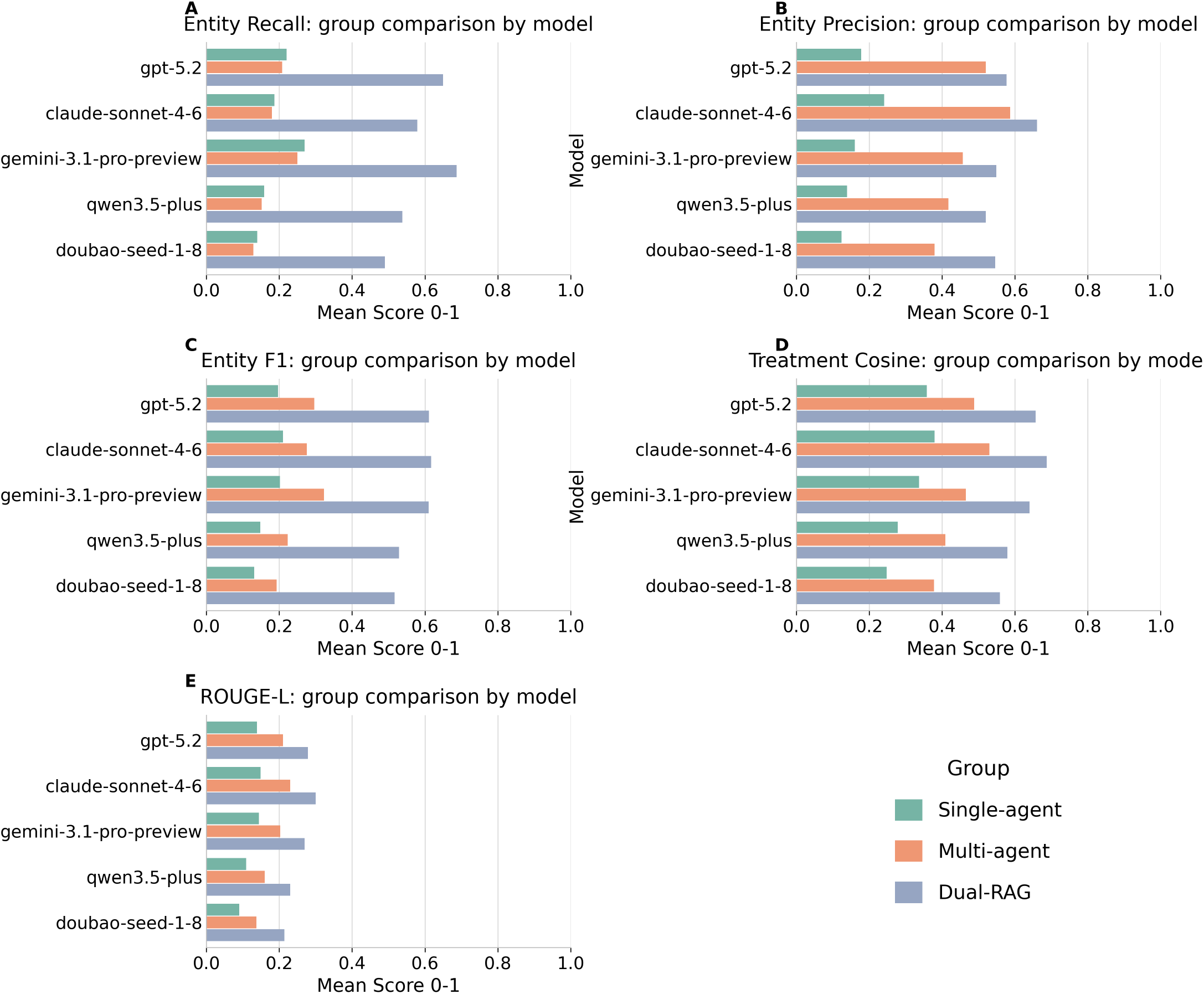
Objective pathology-report performance across architecture groups. **(A)** Entity recall by base model and architecture group. **(B)** Entity precision by base model and architecture group. **(C)** Entity F1 score by base model and architecture group. **(D)** Treatment recommendation cosine similarity by base model and architecture group. **(E)** ROUGE-L by base model and architecture group.

For entity recall, Dual-RAG reached 0.590±0.076 versus 0.196±0.049 for Single-agent and 0.185±0.045 for Multi-agent. Entity F1 followed a similar pattern: 0.578±0.047 versus 0.179±0.034 and 0.264±0.050. Intra-patient retrieval was thus associated with improved entity recovery.

Entity precision showed a different pattern: the multi-agent configuration, which combined multi-agent organization with external knowledge retrieval, raised precision over the single-agent baseline (0.169±0.043 to 0.473±0.078), and Dual-RAG had the highest precision (0.572±0.051). The recall gain was not accompanied by lower precision. In clinical terms, the higher recall indicates that the full framework recovered more of the pathology-report content relevant to management.

The same pattern held for report-level and treatment-support similarity. Treatment similarity rose from 0.321±0.052 and 0.456±0.058 to 0.626±0.051 with Dual-RAG, and ROUGE-L from 0.127±0.024 and 0.190±0.036 to 0.260±0.034.

### 3.3. Blinded expert clinical scoring

In the blinded expert subset, scores were lowest for Single-agent and generally higher for Multi-agent and Dual-RAG. Figure 4 summarizes M6 overall recommendation (Figure 4A) and the M1-M5 component distributions for Single-agent (Figure 4B), Multi-agent (Figure 4C), and Dual-RAG (Figure 4D). Group means are in Table 2. From an implementation perspective, these scores position the framework as draft-report and treatment-support assistance under clinician review rather than as an autonomous decision-maker.

**Figure 4.**
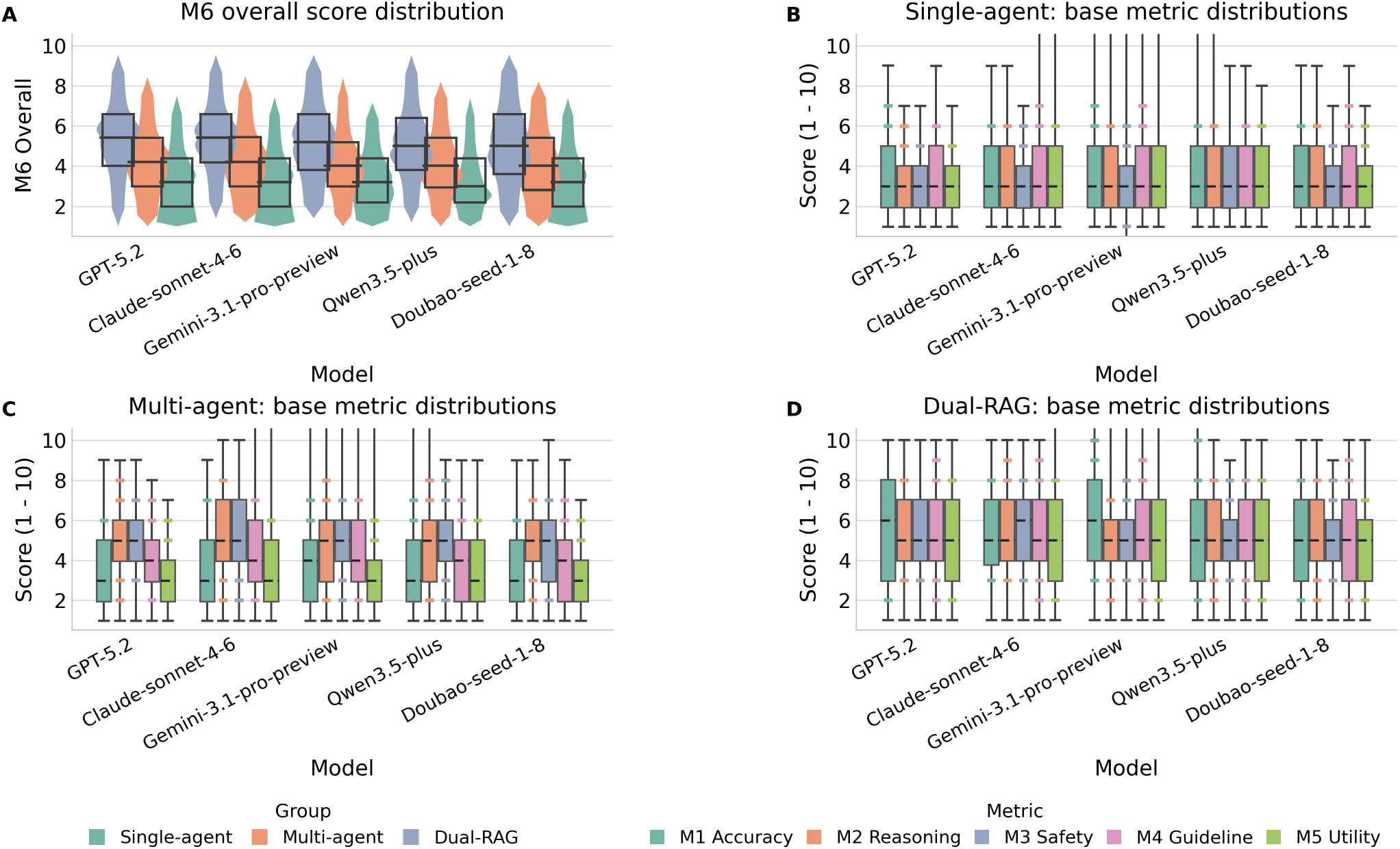
Blinded expert assessment of clinical decision-support outputs. **(A)** Overall recommendation score (M6) across architecture groups within each base model. **(B)** Single-agent score distributions for M1-M5. **(C)** Multi-agent score distributions for M1-M5. **(D)** Dual-RAG score distributions for M1-M5.

**Table 2.**
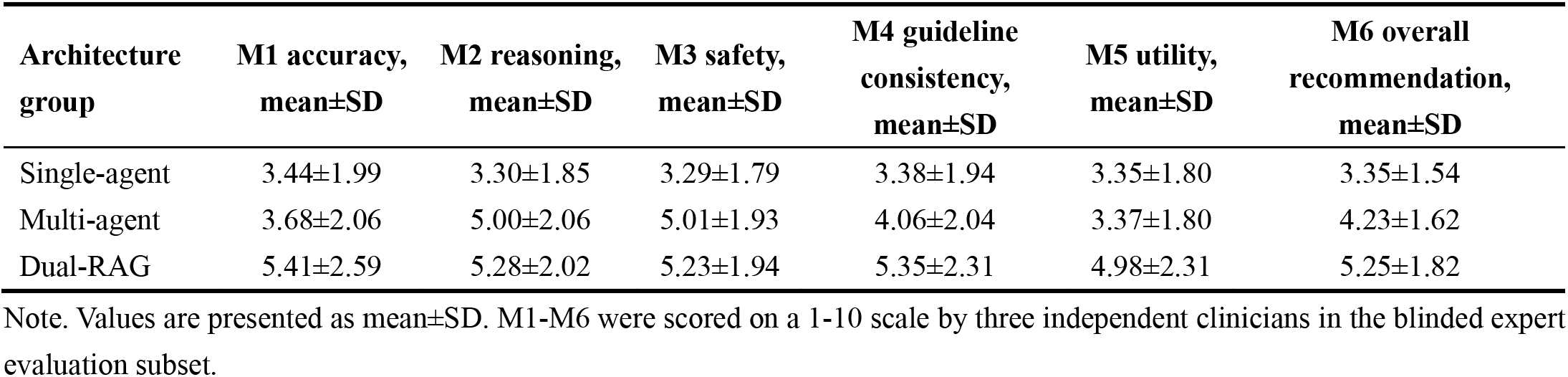
Blinded expert clinical scores by architecture group.

| **Architecture group** | **M1 accuracy, mean±SD** | **M2 reasoning, mean±SD** | **M3 safety, mean±SD** | **M4 guideline consistency, mean±SD** | **M5 utility, mean±SD** | **M6 overall recommendation, mean±SD** |
|---|---|---|---|---|---|---|
| Single-agent | 3.44±1.99 | 3.30±1.85 | 3.29±1.79 | 3.38±1.94 | 3.35±1.80 | 3.35±1.54 |
| Multi-agent | 3.68±2.06 | 5.00±2.06 | 5.01±1.93 | 4.06±2.04 | 3.37±1.80 | 4.23±1.62 |
| Dual-RAG | 5.41±2.59 | 5.28±2.02 | 5.23±1.94 | 5.35±2.31 | 4.98±2.31 | 5.25±1.82 |

Note. Values are presented as mean±SD. M1-M6 were scored on a 1-10 scale by three independent clinicians in the blinded expert evaluation subset.

**Table 3.** Base multimodal large language models, access interfaces, and implementation settings.

| **Base model** | **Provider** | **Interface and version snapshot** | **Decoding settings** | **Max output tokens per call** |
|---|---|---|---|---|
| GPT-5.2 | OpenAI | ChatCompletions API; snapshot gpt-5.2-2025-12-11 | temperature 0.2; top-p 0.9 | 2,048 |
| Claude Sonnet 4.6 | Anthropic | Messages API; snapshot claude-sonnet-4-6 | temperature 0.2; top-p 0.9 | 2,048 |
| Gemini 3.1 Pro Preview | Google | Gemini API; gemini-3.1-pro-preview endpoint, accessed March–June 2026 | temperature 0.2; top-p 0.9 | 2,048 |
| Qwen3.5-Plus | Alibaba Cloud | DashScope compatible-mode API; stable snapshot qwen3.5-plus | temperature 0.2; top-p 0.9 | 2,048 |
| Doubao-Seed-1.8 | ByteDance Volcano Engine | Ark API; stable snapshot doubao-seed-1-8 | temperature 0.2; top-p 0.9 | 2,048 |

Note. All specialized agents within a configuration shared the same backbone model and decoding settings; the model identifier was logged for every call. Snapshot identifiers correspond to the interface versions available between March and June 2026.

Single-agent outputs had the lowest mean scores across all six dimensions: M1 accuracy 3.44±1.99, M2 reasoning 3.30±1.85, M3 safety 3.29±1.79, M4 guideline consistency 3.38±1.94, M5 utility 3.35±1.80, and M6 overall 3.35±1.54. Multi-agent scored higher on several dimensions, notably M2 (5.00±2.06), M3 (5.01±1.93), M4 (4.06±2.04), and M6 (4.23±1.62).

Dual-RAG had the highest mean scores across all six dimensions: M1 5.41±2.59, M2 5.28±2.02, M3 5.23±1.94, M4 5.35±2.31, M5 4.98±2.31, and M6 5.25±1.82, indicating higher expert-rated treatment-support quality for the full framework, though the moderate absolute M6 score indicates a decision-support approach needing further refinement and prospective evaluation.

### 3.4. Cross-centre consistency and token efficiency

Cross-centre analyses examined whether the patterns held across the two centres. Objective metric distributions were summarized by centre (Supplementary Fig. 1a), expert M6 results by centre and base model (Supplementary Fig. 1b), and case-level mean M6 distributions compared between centres (Supplementary Fig. 1c). The architecture-level trends were broadly similar with no major reversal, supporting descriptive cross-centre consistency rather than broad generalizability.

The mean number of model calls per case was 1.0 for the single-agent configuration, which reviewed the complete image set within a single call by design, 5.0±0.3 for the multi-agent configuration, and 7.2±0.6 for Dual-RAG, with the additional calls arising from retrieval rounds and retrieval-triggered re-checking; the counts varied little across base models within each group because the orchestration pipeline was model-agnostic. Token efficiency was a feasibility measure, not a clinical outcome. Supplementary Fig. 1d summarizes mean token consumption per case by base model and group. Dual-RAG showed lower token consumption, consistent with restricting image review to retrieved patient-specific subsets during multi-agent reasoning.

### 3.5. Expert reliability in blinded scoring

Inter-rater reliability was measurable across the six dimensions (Supplementary Fig. 2a). ICC(2,1) was higher for M6 overall (0.846) and M1 accuracy (0.806), followed by M4 (0.726), M2 (0.654), M3 (0.559), and M5 utility (0.483); the lower agreement for some components, particularly clinical utility, suggests these remained more subjective.

Pairwise Pearson correlations for M6 showed consistent ranking among the three raters: 0.933 for A versus B (Supplementary Fig. 2b), 0.907 for A versus C (Supplementary Fig. 2c), and 0.886 for B versus C (Supplementary Fig. 2d). Detailed ICC estimates and pairwise correlations are in Supplementary Table 2, supporting the reliability of blinded scoring for the overall recommendation. These findings supported the reliability of the blinded scoring process for the overall recommendation dimension, while remaining distinct from evidence of clinical effectiveness.

Taken together, the evaluation showed higher pathology-report agreement, higher expert-rated treatment-support scores, descriptive two-centre consistency, lower token consumption, and measurable expert-rating reliability for the full framework.

## 4. Discussion

This retrospective evaluation suggests the multi-agent, dual-retrieval framework achieved higher patient-level pathology-report agreement and higher expert-rated treatment-support quality than the comparators, with a consistent pattern across base models, descriptive two-centre consistency, lower token consumption, and measurable expert agreement. These findings reflect retrospective output evaluation rather than clinical efficacy or improved outcomes.

This study targets a different problem from most colonoscopy AI. The strongest evidence concerns real-time computer-aided detection, where trials and meta-analyses show higher polyp or adenoma detection [8,9,20]. Computer-aided diagnosis has been studied for lesion characterization, including diminutive polyp histology [21]. These systems target measurable procedural tasks, with pragmatic evidence clarifying community performance [22]. The present framework does not replace detection or characterization systems; its target is downstream patient-level synthesis, organizing images, pathology-oriented content, and guideline-oriented treatment-support language into a coherent output, consistent with endoscopy AI position statements emphasizing task-specific value, meaningful endpoints, and careful evaluation before implementation [23].

Intra-patient visual retrieval is best understood from the structure of colonoscopy data. An examination may contain repeated frames, variable quality, and sparse but important evidence, and exposing a multimodal model to long, redundant context raises burden while making relevant evidence harder to use. Work on large language models shows both broad knowledge encoding and difficulty using long context [24,25]. Intra-patient retrieval narrows the visual evidence space to images from the same examination while preserving the patient-level unit, unlike conventional retrieval-augmented generation, which retrieves external documents [14]. The finding that the full framework outperformed the multi-agent configuration without intra-patient retrieval is consistent with intra-patient evidence selection aiding long image-set interpretation, though this remains a retrospective hypothesis rather than a proven clinical mechanism.

External knowledge retrieval and multi-agent organization warrant similar restraint. External knowledge retrieval can provide context for surveillance and treatment-support language [5,6], but retrieval does not ensure material is current, complete, correctly interpreted, or patient-appropriate; medical retrieval may reduce some unsupported generation yet still fail when context is irrelevant or poorly weighted [15,16]. The multi-agent design separates visual review, diagnostic synthesis, consistency checking, and treatment-support generation, and critique-oriented methods support adding explicit checking stages [17,26]. Nevertheless, these agents are computational roles, not autonomous clinical reasoners, and their outputs require clinician interpretation because large language models can produce plausible but incorrect content [13,24].

The expert-scored evaluation is deliberately bounded. Blinded clinician scoring complements automatic report metrics but is not a surrogate for patient outcomes, and the moderate absolute scores indicate a need for refinement before prospective workflow evaluation. Human oversight is an active component of evaluation: studies of clinical AI show reliance, automation bias, and interface design shape responses to outputs [27]. The appropriate framing is decision support with clinician accountability, not automation of diagnosis or treatment. Within this framing, the observed gains are implementation-relevant: they suggest that intra-patient retrieval can reduce the burden of reviewing long image sets and lower computational cost while preserving clinician oversight. In practical terms, the mean overall recommendation score of 5.25±1.82 corresponds to outputs that typically required clinician review and correction of individual recommendations before use, rather than outputs that could be accepted unchanged.

The reliability and efficiency findings add limited context. Inter-rater reliability supported consistency in blinded scoring, particularly for the overall recommendation, and ICC-based reporting is appropriate for such agreement [19]. Lower agreement for some components suggests expert assessment of reasoning, safety, guideline alignment, and utility is partly subjective, arguing for structured rubrics rather than replacing expert review with automatic metrics. Lower token consumption is relevant to feasibility, cost, and scalability but is not evidence of clinical utility, and a more efficient system can still be inadequate if retrieval, synthesis, or recommendation is unreliable.

Several limitations apply. The study was retrospective and two-centre, so the cross-centre consistency should not be generalized without further validation. Demographic and lesion-distribution variables were unavailable for stratified analyses. Expert evaluation used a subset rather than the full cohort, and the study included no prospective workflow-integrated validation, clinician-in-the-loop deployment, or outcome assessment, so it cannot show whether output-level gains yield safer decisions, better workflows, or improved outcomes. Results also depended on the base models and their version stability. More broadly, medical imaging AI performance can be shaped by heterogeneous designs, reporting limitations, and incomplete external validation [28]. These concerns apply especially to multimodal generative systems, where visual interpretation and text generation vary across cases. Because the reference standards were constructed from pathology reports issued at the two participating centres, the agreement metrics may partly reflect local reporting conventions and institutional practice patterns, and the agreement between system outputs and these reference standards should be interpreted with this context in mind.

Additional limitations relate to retrieval and output generation. Intra-patient retrieval may omit relevant images, favour salient but less informative frames, or amplify artifacts, and external knowledge retrieval may select incomplete or mismatched guidance. The moderate absolute expert scores indicate the outputs were not consistently at a level supporting clinical use without substantial review. In addition, because the configurations differ in the number of model calls per case by design, the comparison evaluates alternative system architectures for the same task rather than equalized inference budgets; token consumption is therefore reported alongside performance to make the computational trade-offs explicit. In addition, the retrieval parameters, including Top-K and the similarity threshold, were fixed a priori and were not formally swept in sensitivity analyses; quantifying sensitivity to these choices remains for future work.

Future work should move toward prospective, multi-centre validation with broader case mix and explicit reporting of demographic, lesion, pathology, and examination-quality variables. Clinician-in-the-loop studies are needed to determine how gastroenterologists use the generated content, whether it changes decisions, and whether it introduces overreliance or review burden. Prospective protocols should follow AI-specific reporting guidance for decision-support systems and trials [29–31], with transparent documentation of model versions, prompts, retrieval sources, and failure modes. Development should also address uncertainty estimation, auditability of retrieved images and guideline passages, calibration of outputs, and standardized evaluation of workflow impact, helping align future evaluations with clinically meaningful use cases while preserving appropriate caution [32,33]. Structured frameworks for evaluating large language models and agent-based systems in healthcare, together with emerging expert consensus on the retrospective evaluation of large language model applications in clinical scenarios, provide useful templates for designing and reporting such studies [34,35].

## 5. Conclusions

In this retrospective two-centre evaluation, organizing multimodal large language model reasoning as multi-agent task decomposition with intra-patient visual retrieval and external knowledge retrieval was associated with higher pathology-report agreement and expert-rated treatment-support quality at lower token consumption, supporting further refinement and prospective, workflow-integrated evaluation rather than immediate clinical use. These findings should be interpreted in light of the study’s retrospective design, the scoring of a 200-case subset rather than the full cohort, and endpoints that captured output quality and agreement rather than clinical outcomes or downstream changes in management. Prospective, workflow-integrated studies will be needed to establish clinical usefulness, safety, and generalizability.

## Data Availability

The datasets generated and/or analysed during the current study are not publicly available owing to institutional data-sharing and patient-privacy restrictions but are available from the corresponding author on reasonable request, subject to institutional data-sharing policies and ethics approval.

## Ethics approval and consent to participate

This study was approved by the Medical Research Ethics Committee of the First Affiliated Hospital of University of Science and Technology of China (Anhui Provincial Hospital) (approval no. 2025KY582; approved 26 November 2025). The study was a retrospective evaluation that used only de-identified clinical data and involved no prospective patient contact, intervention, or biospecimen collection. Because only de-identified retrospective data were used, the Medical Research Ethics Committee waived the requirement for informed consent, and the ethics committee of the Anhui Medical University-affiliated hospital accepted the approval of the coordinating centre through local ethics reliance procedures (acknowledgement no. LL-2025-114); the waiver applied to both participating centres. All procedures were performed in accordance with the Declaration of Helsinki and relevant national regulations.

## Consent for publication

Not applicable. The manuscript does not contain any individual person’s identifiable data; all colonoscopy images and pathology data were de-identified and analysed in aggregate.

## Author contributions

Tong Wu: conceptualization, methodology, software, formal analysis, data curation, and writing – original draft. Zhenxing Cheng: supervision, clinical validation, project administration, and writing – review and editing. Weijia Zhai: data curation and investigation. All authors read and approved the final manuscript.

## Detailed disclosure of AI use in research and manuscript development

Generative artificial intelligence or AI-assisted technologies were not used by the authors to write or edit this manuscript, and no such tools were used in the collection, analysis, or interpretation of the study data. Large language and multimodal models appear in this work only as the object of study, as evaluated and described in the Methods; all study conduct, verification of outputs, and decision-making remained under the authors’ control. The authors reviewed and take full responsibility for the content of the published article.

## Code availability

The custom code used in this study, including the fixed agent prompt templates, is not publicly available for institutional and proprietary reasons but is available from the corresponding author on reasonable request.

